# Mapping the Tissue-Specific Regulatory and Chromatin Landscape of Diabetes Risk Variants at Single-Cell Resolution

**DOI:** 10.64898/2026.12.07.26369902

**Authors:** Madhusmita Rout, Kylie Williams, Stephen C J Parker, Nadav Ahituv, Dharambir K Sanghera

**Author notes:** **Corresponding Author:**Dharambir K. Sanghera, PhD, FAHA, Department of Pediatrics, College of Medicine, University of Oklahoma Health Sciences Center, 940 Stanton L. Young Blvd., Rm 317 BMSB, Oklahoma City, OK 73104, USA.

## Abstract

**Background:** Genome-wide association studies (GWAS) have identified numerous loci associated with cardiometabolic diseases, yet the cellular and regulatory mechanisms underlying these associations remain incompletely understood. We integrated single-cell transcriptomics, chromatin accessibility, genetic colocalization, and fine-mapping to investigate the cellular context and regulatory features of type 2 diabetes (T2D)-associated genetic loci.

**Methods:** We performed single-cell RNA sequencing (scRNA-seq) of peripheral blood mononuclear cells (PBMCs) from individuals with T2D and controls, followed by validation using independent single-cell datasets from multiple tissues. We integrated prioritized GWAS associations and metabolite quantitative trait locus (mQTL) associations from earlier studies with available single-cell chromatin accessibility (scATAC-seq) profiles from muscle and blood cells to characterize cell-type-specific regulatory landscapes.

**Results:** PBMC profiling revealed altered immune-cell composition, including increased classical monocytes in individuals with T2D and higher proportions of naïve CD4+ T cells and CD8+ NKT-like cells among individuals with obesity. *MAP3K1*, a previously identified GWAS locus, showed increased expression in B and T cells in T2D and was expressed across pancreatic, endothelial, and mesenchymal cell populations. Two variants, rs1491150559 and rs885160, mapped to a highly accessible regulatory region overlapping the MAP3K1 core promoter, with cell-type-specific accessibility patterns across immune and skeletal muscle cells. We also identified a regulatory hotspot at *PTPRC* (CD45), characterized by accessible chromatin regions in T cells, endothelial cells, and type II muscle fibers. This accessible chromatin region overlapped a previously reported mQTL for lysophosphatidylcholine (LPC O-16:0), which colocalized with cardiometabolic phenotypes.

**Conclusions:** Our study provides the first functional characterization of two post-GWAS regions, *MAP3K1* and *PTPRC/CD45,* using scATAC-seq and scRNA-seq to define how non-coding variants modulate chromatin activity and gene regulation across cell types. These findings advance the functional interpretation of non-coding genetic variation and provide a foundation for understanding the cellular mechanisms underlying T2D susceptibility and cardiometabolic disease heterogeneity.

## Introduction

Genome-wide association studies (GWAS) have substantially advanced our understanding of the genetic architecture of cardiometabolic diseases by identifying hundreds of gene loci associated with traits such as type 2 diabetes (T2D), coronary artery disease (CAD), obesity, and related metabolic phenotypes (1). Fine-mapping and expression quantitative trait locus (eQTL) studies have helped identify risk variants and genes at trait-associated loci. However, characterizing the molecular mechanisms at a single locus remains elusive because disease phenotypes are heterogeneous and complex, and more than 90% of GWAS-identified variants fall outside protein-coding regions. GWAS also provide limited information about the specific cell types in which disease-associated variants exert their effects. This limitation is particularly relevant to cardiometabolic disease, which involves complex interactions among immune, vascular, metabolic, and endocrine cell populations (2). Consequently, identifying disease-associated genes at the population level does not necessarily reveal whether they exert their biological effects in immune, endothelial, smooth muscle, pancreatic, or other disease-relevant cells. Defining these cellular contexts is essential to understanding how genetic susceptibility leads to changes in cellular function and disease phenotypes.

Single-cell RNA sequencing (scRNA-seq) navigates these limitations by providing an understanding of the cellular mechanisms that govern the pathophysiology of the disease by studying gene expression at the individual cell level and identifying cell-type-specific transcriptional machinery that may be masked in bulk analyses (3, 4). In addition to defining cellular heterogeneity, integration of scRNA-seq with genetic association data can help connect GWAS-implicated genes with the specific cell populations in which they are transcriptionally altered (5). Single-cell and epigenomic approaches, including chromatin accessibility profiling, can further identify regulatory elements and cell-specific chromatin states surrounding disease-associated variants, providing a framework for interpreting non-coding genetic variation (6).

Cardiometabolic diseases, including obesity, insulin resistance, T2D, and CAD, are classified as chronic adaptive immune dysregulation because immune dysregulation drives systemic inflammation, or meta-inflammation. Our recent metabolome GWAS study identified a metabolite quantitative trait locus (mQTL) represented by *PTPRC/CD45* associated with cardiometabolic disease via a T-cell-regulated inflammatory pathway (7). However, the exact role of inflammation in cardiometabolic diseases remains poorly understood. Because of complex metabolic network interactions, the paradoxical nature of targeted signaling, patient heterogeneity, and gender differences, current anti-inflammatory drugs have performed poorly in treating inflammation in these conditions (8, 9). In this study, we generated scRNA-seq profiles from 12 individuals with diabetes and healthy controls using peripheral blood mononuclear cells (PBMCs). We aimed to identify differentially expressed genes and examine cell type-specific RNA expression signals that differentiate cases and controls, and to validate findings across independent scRNA-seq datasets from PBMCs and pancreatic tissues. Additionally, using single-cell ATAC-seq (Assay for Transposase-Accessible Chromatin using sequencing) datasets, we sought to functionally characterize the previously identified GWAS loci by identifying and fine-mapping chromatin accessibility QTLs (caQTLs) and RNA eQTLs detected within the GWAS peak regions. Using integrated single-cell epigenomic, transcriptomic, and colocalization analyses, we identified immunoregulatory mechanisms associated with cardiometabolic disease and reflected in chromatin modulation in cellular contexts at two previously identified GWAS genes, *MAP3K1* and *PTPRC* (CD45), associated with T2D and cardiometabolic disease phenotypes (7, 10).

## Materials and methods

### Ethics approval and informed consent

All participants provided written informed consent, and the institutional review board (IRB) approved the study. All study protocols and consent documents were reviewed and approved by the University of Oklahoma Health Sciences Center IRB #2911, as described previously (11–13). All human studies reported in this manuscript abide by the Declaration of Helsinki principles (1975, revised in 2013).

### Study subjects

We obtained PBMCs from 12 participants of mixed ethnicities recruited in June 2026 at the University of Oklahoma Health Sciences Center. We diagnosed T2D based on medical records, including symptoms and antidiabetic medication use, in accordance with the American Diabetes Association guidelines described earlier (14, 15). Non-diabetic (ND) controls were selected based on a fasting blood glucose (FBG) < 100.8 mg/dL (5.6 mmol/L), as previously described (15–17). CAD was considered if there was use of nitrate medication (nitroglycerin), electrocardiographic evidence of angina pain, coronary angiographic evidence of severe (greater than 50%) stenosis, or echocardiographic evidence of myocardial infarction; diagnosis was based on the date of coronary artery bypass graft (CABG) or angioplasty and medication usage obtained from patient records, as described previously (15, 18). Body mass index (BMI) was calculated as [weight (kg)/height (m^2^)]. We recorded waist and hip circumferences using a tape measure. For using BMI thresholds for obesity, we used the World Health Organization’s (WHO) guidelines (19). Blood pressure (BP) was measured twice after a 5-minute seated rest period with the participant’s feet flat on the floor. Serum lipids [total cholesterol (TC), triglycerides (TGs), high-density lipoprotein cholesterol (HDL-C), and low-density lipoprotein cholesterol (LDL-C)] were measured using standard enzymatic methods (Roche, Basel, Switzerland) as described previously (15, 18, 20–22).

### PBMC collection and isolation

A standardized protocol was followed to isolate PBMCs from venous blood samples (up to 10 mL) collected in EDTA-treated vacutainer tubes. Approximately 200 µL of blood was fixed using the Evercode blood fixation kit (Parse Biosciences, Seattle, WA, USA), and PBMCs were isolated using the EasySep Direct Human PBMC Isolation Kit (STEMCELL Technologies, Vancouver, BC, Canada). We suspended the isolated PBMCs in sample dilution buffer (Parse Biosciences, Seattle, WA, USA) containing 5% dimethyl sulfoxide (DMSO) and stored them at −80°C until use.

### Preparation of single-cell suspensions and sequencing

PBMCs were dissociated into single cells using Parse Biosciences single-cell procedures. We barcoded 99,960 cells from 12 donors, averaging approximately 8330 cells per donor. These cells were processed with the Single Cell Whole Transcriptome Kit v4 (Parse Biosciences, Seattle, WA, USA) for library construction. Using split-pool combinatorial barcoding (Evercode technology), we generated 8 sublibraries from 12 samples. We sequenced the scRNA-seq libraries on the Illumina NovaSeq platform, generating 2,372,681,522 reads.

### scRNA-seq alignment, preprocessing, and QC

Fastq files from the 8 sublibraries were demultiplexed into 12 samples using the split-pipe pipeline (v1.0.4p) from Parse Biosciences. The human reference genome GRCh38/hg38 was used to map and quantify gene expression. Single-cell data integration and normalization were performed using the Trailmaker platform (Parse Biosciences, Seattle, USA). Data were normalized via the LogNormalize method using the Seurat package (23). To capture global biological variability, we identified the top 2,000 highly variable genes and integrated the dataset using the Harmony method. For downstream dimensionality reduction, we retained 30 Principal Components (PCs), which explained 19.07% of the total variance. We excluded no default gene categories (ribosomal, mitochondrial, or cell cycle genes) at this stage, and we did not downsample. Non-linear dimensionality reduction and unsupervised cell clustering were performed. Dimensionality reduction was executed via Uniform Manifold Approximation and Projection (UMAP) with a minimum distance of 0.3 and a Cosine distance metric. We then performed unsupervised graph-based clustering using the Leiden algorithm with a resolution parameter of 0.4. Cells were visualized via an embedding plot colored by cell sets to identify distinct cell populations. Differentially expressed genes (DEGs) segregated into two categories (1) diabetic cases vs controls and (2) obese vs lean were identified using the FindAllMarkers function from the Seurat (5.5.1) R package with the following parameters: only.pos = TRUE, logfc.threshold = 0.25, min.pct = 0.1, test.use = ‘wilcox’, latent.vars = c(‘nFeature_RNA’). Volcano plots were constructed using the ggplot2 package (v3.5.1) in R (v4.3.3). The DEGs were sorted by average log2 (fold change), with a minimum log2 (fold change) of 0.25 and a maximum adjusted p-value of 0.05. The dot plots for selected DEG expression in cell types were constructed using the Trailmaker platform (Parse Biosciences, Seattle, USA).

### Validation in independent scRNA-seq datasets

We validated genes with significant expression in pancreatic beta and endothelial cells using a comprehensive single-cell transcriptome atlas of 245,878 human islet cells from 48 individuals across non diabetic, prediabetic, and diabetic states. (GSE221156) (24). DEGs that were significantly expressed in immune cells such as T, B, and monocytes were validated in a combined human scPBMC dataset of 10 T2D individuals (GSE268210) (25) and 11 healthy control subjects (GSE244515) (26).

### Statistical analysis

The clinical and demographic variables were summarized using the mean for continuous variables and percentages for categorical variables using SPSS software version 31 (IBM, New York City, USA).

### Single-cell variant discovery and fine mapping

Genetic variants were identified from aligned scRNA-seq BAM files using cellSNP-lite (v1.2.4) in Mode 2, which performs genome-wide/chromosome-level pileup and variant detection without requiring a predefined SNP list (27). cellSNP-lite scans sequencing reads at each genomic position and assigns reads to individual cells using cell-barcode information. We excluded reads that did not meet the predefined alignment and quality-control criteria. Within each cell, reference and alternative allele counts were quantified using reads or unique molecular identifiers (UMIs), where applicable. Candidate variants were subsequently filtered according to predefined coverage and allele-frequency criteria to retain high-confidence variants. For each retained variant, univariate regression analysis was performed to evaluate its association while adjusting for age, sex, BMI, and disease status. Effect estimates and standard errors from the regression models were used as input for Bayesian fine-mapping using the Sum of Single Effects (SuSiE) framework (28). SuSiE was used to deconstruct the association signal into multiple potential single-effect components and to estimate the posterior inclusion probability (PIP) for each variant. Variants with higher PIP values were considered more likely to contribute to the observed association signal, and credible sets were used to characterize sets of variants accounting for the posterior probability of the underlying signal as we described previously (7).

### Chromatin accessibility profiling of gene-specific polymorphisms in immune and skeletal muscle lineages

To characterize cell-type-specific epigenetic landscapes around targeted functional variants within a given gene, we integrated single-cell chromatin accessibility profiles from human PBMC profiles obtained via the 10X Genomics Chromium ATAC v2 platform (10,246 nuclei) and structural lineage profiles derived from 287 frozen human skeletal muscle biopsies representing ∼500,000 nuclei (29) using Seurat (v5.5.1) and Signac (v1.17.1). After strict, uniform quality-control filtering based on transcription start site (TSS) enrichment, nucleosome signals, and fragment counts, we normalized peak-by-cell matrices via term frequency-inverse document frequency (TF-IDF) transformation. We projected them into low-dimensional space using singular value decomposition (SVD). Graph-based shared nearest neighbor (SNN) clustering and logistic-regression-based differential accessibility testing (FindMarkers) were used to define distinct lineages, including immune subsets (T cells, B cells, monocytes, dendritic cells, natural killer (NK) cells) (30). High-density public variant networks were streamed programmatically from the UCSC Genome Browser database using the dbSNP155Common schema to establish symmetric ±25 kb operational windows around target variants. Finally, lineage-specific genomic track stacks integrating variant scatter profiles, cell-type fragment coverages, consensus peak calls, and RefSeq gene annotations were vertically compiled using the patchwork programmatic assembly framework to ensure absolute coordinate and scale alignments across both tissue environments (29).

## Results

**Supplementary Table 1** presents the clinical and demographic characteristics of the study participants. As expected, cases had a higher mean BMI (37.3±10.2) than controls (30.3±5.3). Similarly, mean waist (110.5±20.3 cm), and plasma TG (126.7±50.9 mg/dL) levels were higher in cases compared to controls (**Supplementary Table 1**). Most of the T2D patients had other cardiometabolic complications, including CAD, hypertension, and kidney diseases, while the controls were healthy.

### scRNA-seq identifies multiple cell clusters in PBMCs

After filtering out low-quality cells, we analyzed 77,730 PBMCs. We used UMAP to cluster PBMCs by immune cell type and by case (40,556 cells), control (37,174 cells), obese (40,275 cells), and lean (37,455 cells) (**Figure 1**). Integrating scRNA-seq data using the Harmony method revealed no obvious specimen-derived bias. Clustering analysis identified 11 major immune cell types annotated by marker genes, including plasmacytoid dendritic cells, basophils, myeloid dendritic cells, macrophages, plasma B cells, classical monocytes, pre-B cells, naïve CD4+ T cells, naïve B cells, CD8+ NKT-like cells, and memory CD4+ T cells (**Figure 1A**). It showed broad, consistent integration across cases and controls, and across obese and lean individuals, with no apparent specimen-driven clustering after Harmony correction. Density plots showing UMAP projections of PBMCs from cases and controls and obese and lean individuals were well integrated without batch effects (**Figure 1B and C**). The average proportion of immune cell types varied across individual samples in cases and controls (**Figure 2A**). Immune cell type composition also differed between combined cases and controls, with cases showing higher proportions of classical monocytes than controls (**Figure 2B**). Similarly, we observed variation in immune cell types among individual obese vs. lean samples (**Figure 2C**) and higher proportions of naïve CD4+ T cells and CD8+ NKT-like cells in combined obese samples (**Figure 2D**).

**Figure 1:**
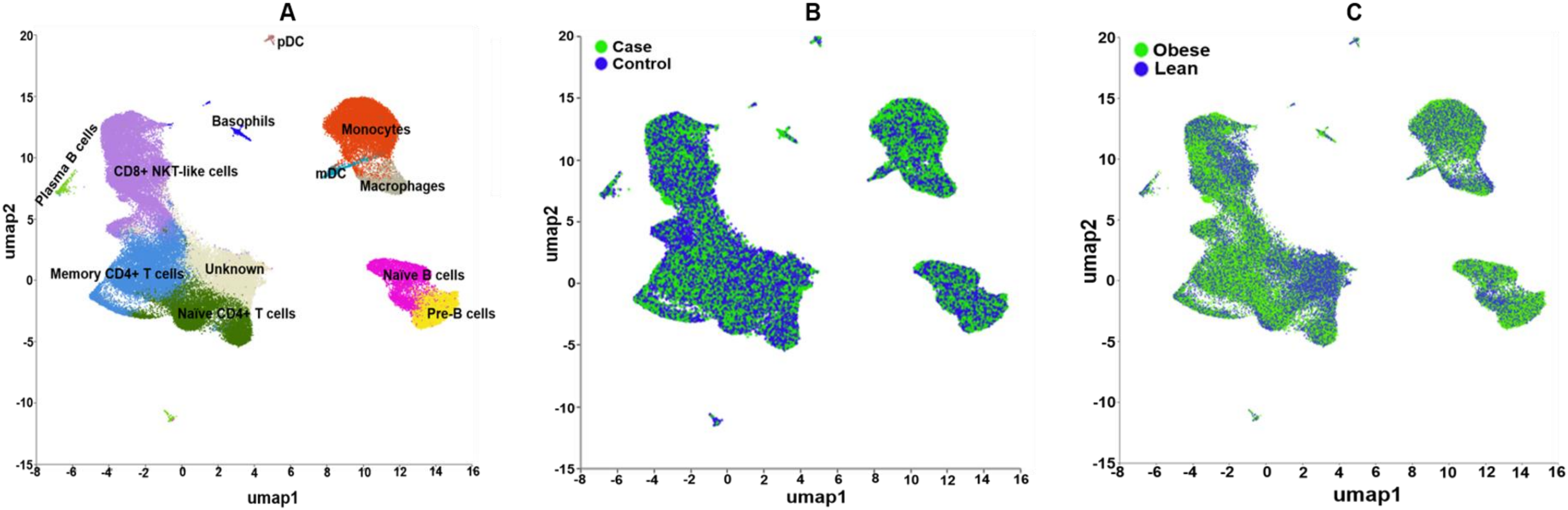
(**A**) The UMAP projection of 77,730 single-cell PBMCs identifies major immune cell types; (**B**) Density plot showing UMAP projection of PBMCs from cases (40,556 cells) and controls (37,174 cells); (**C**) Density plot showing UMAP projection of PBMCs from obese (40,275 cells) and lean (37,455 cells) individuals

**Figure 2:**
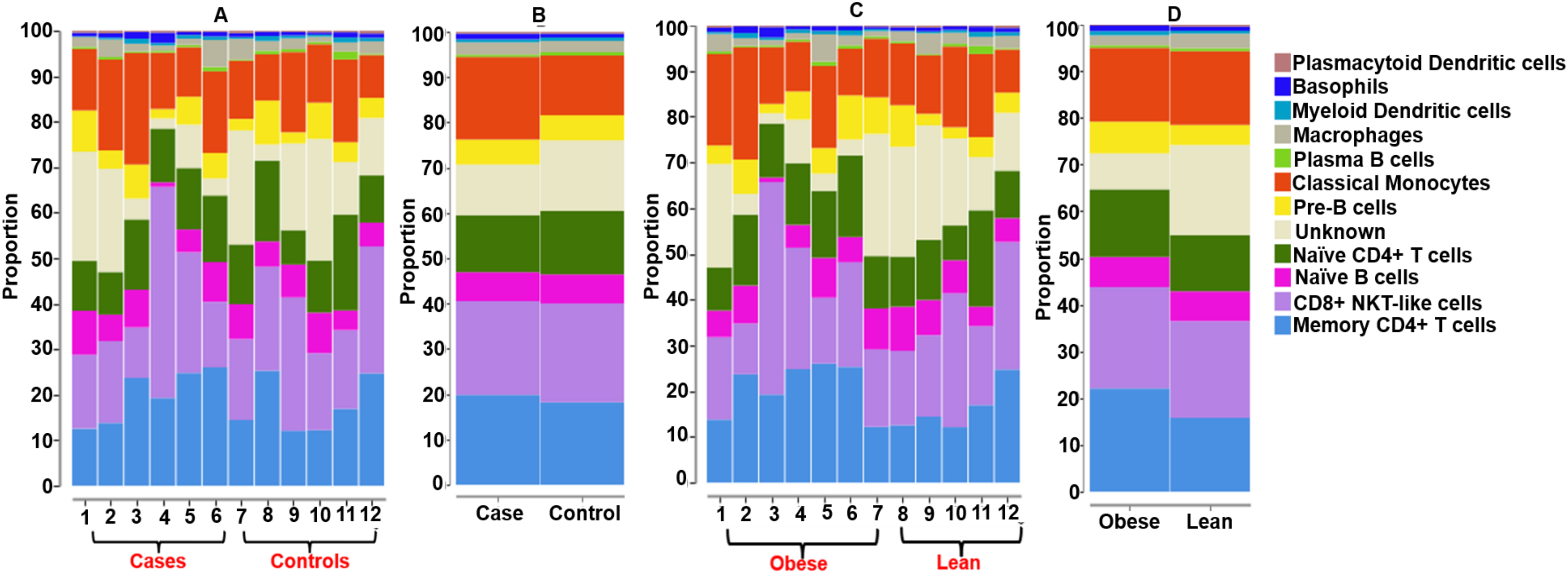
Stacked bar plots showing the average proportions of each immune cell type in PBMCs: (**A**) diabetic cases vs controls, (**B**) combined cases vs controls, (**C**) obese vs lean, and (**D**) combined obese vs lean. PBMC: Peripheral blood mononuclear cells

### Detection of DEGs between cases and controls across cell types

To identify significant genes in cases and understand their roles, we analyzed DEGs between cases (40,556 cells) and controls (37,174 cells) and visualized the results in a volcano plot. (**Figure 3A**). Significantly upregulated genes included *COL19A1*, *SAMD12*, *FNDC3B*, *MEGF9*, *DYSF*, and *MAP3K1*, while *XIST*, *RPL10*, *HLA-B*, *B2M*, and *IL7R* were significantly downregulated (**Figure 3A**). Single-cell dot plot profiling across immune and pancreatic cell types mapped expression density for top candidates; *MAP3K1* showed strong expression across immune cell types, including memory CD4+ T cells, pre-B cells, and macrophages. In the pancreas, *MAP3K1* expression was localized to mesenchymal cells, endothelial cells, and immune system cells (**Figure 3B**). Violin plots quantifying log-normalized *MAP3K1* expression confirmed highly significant cell-type-specific differential expression between cases (282,132 cells) and controls (136,903 cells) across distinct immune lineages. In both B and T cells, *MAP3K1* expression was significantly upregulated in cases compared to controls (p = 1.7 × 10^-16^ and p = 5.8 × 10^-75^, respectively), establishing *MAP3K1* as a statistically robust biomarker of cellular stress within the lymphoid compartment (**Figure 3C**).

**Figure 3:**
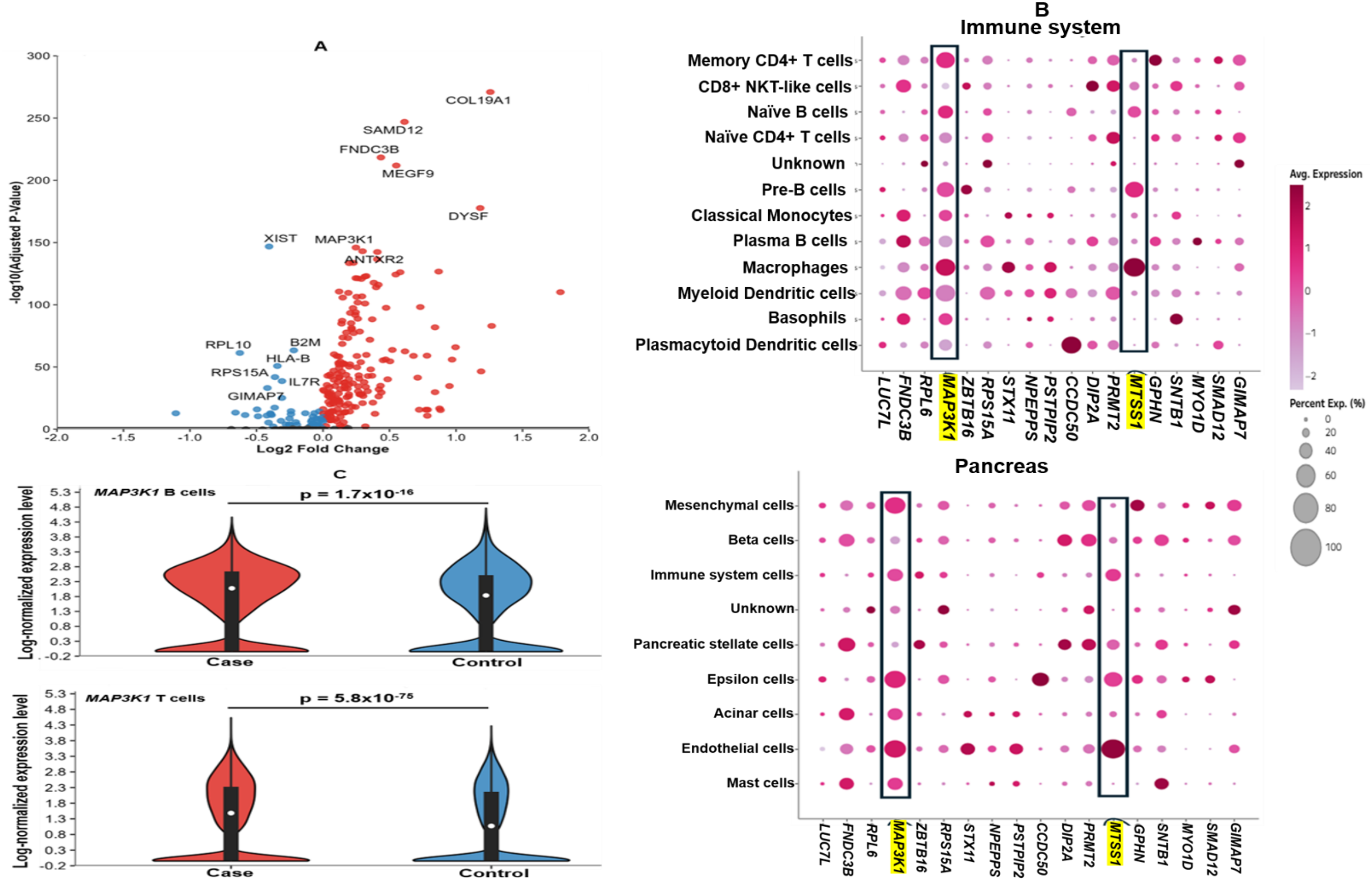
(**A**) Volcano plot showing differentially expressed genes between cases (40,556 cells) and controls (37,174 cells). (**B**) Single-cell RNA-seq analysis identified marker genes in different immune cells and pancreatic cell types. *MAP3K1* and *MTSS1* were upregulated across most immune and pancreatic cell types, showing significant activation signatures. Dot size represents the percentage expressed; color intensity represents the increased expression in each cell type. (**C**) Violin plot showing differences in *MAP3K1* expression in B and T cells from 282,132 and 136,903 single-cell PBMCs, with significant differences between cases and controls.

### Integrative fine-mapping of MAP3K1 and PTPRC using single-cell

Previous fine-mapping analysis by FUMA of chromosome 1q31.1-q31.3, we identified a metabolite QTL (LPC O-16:0) represented by key signal (rs558096054; p value p=9.4×10^-10^) in the *PTPRC/CD45* gene region adjoining the *CRB1*, and *DENND1B* genes (7). This region showed strong chromatin interactions with several other genes, including *CFHR5*, *KIF14*, *ZNF281*, *ZBTB41*, *NEK7*, and *KCNT2*, which are associated with cardiometabolic traits in the GWAS catalog (**Figure 4A and B**). The same QTL variant was associated with increased CAD risk (rs558096054; p=2.3×10^-6^) (**Figure 4C**) (7). Previous GWAS analyses also identified the *MAP3K1* region, represented by rs1491150559, as associated with increased T2D risk, with an OR of 1.11 (95% CI: 0.99-1.22; p=0.003). GWAS and colocalization analysis identified rs7724841 to be associated with increased T2D risk in the *MAP3K1* region with an OR of 1.55 (95%CI: 1.34-1.77; p=6.49×10^-8^) (PIP = 0.99) in Asian Indians and an OR of 1.32 (95%CI: 0.74-1.89; p=3.34×10^-13^) (PIP = 0.98) in Europeans (31).

**FIGURE 4:**
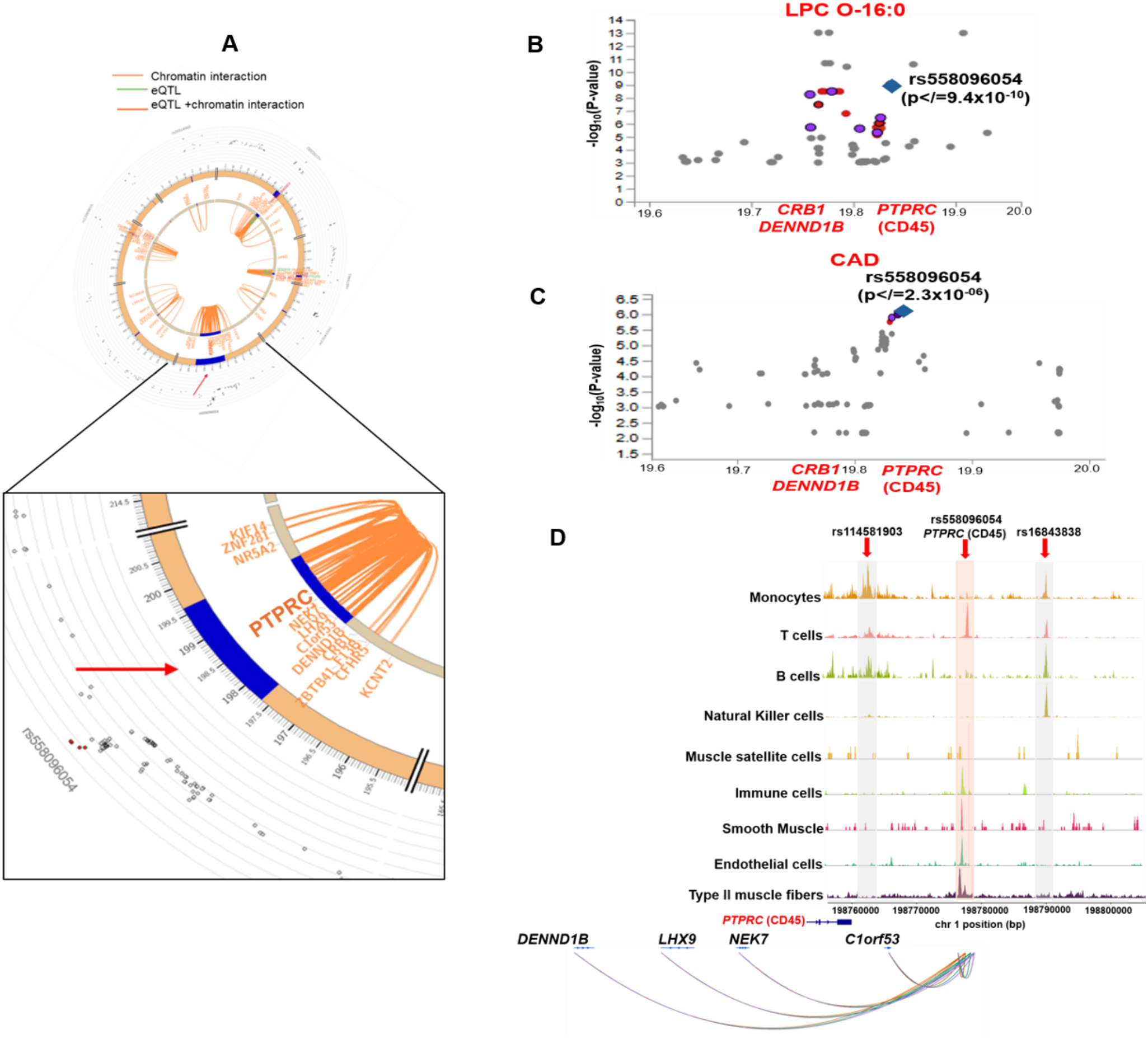
(**A**) Circos plot depicting the colocalization of the eQTL *CRB1*, *DENND1B*, and *PTPRC* region (chromosome 1q31.1-q32.1), showing cis-eQTL interaction and chromatin interaction with other genes on chromosome 1, Regional association plot of Chromosome 1 (197,201,504–198,757,476) region showing association with (**B**) LPC O-16:0 and (**C**) CAD identified by the top variant (rs558096054) in the *PTPRC* by FUMA, (**D**) Using snATAC-seq data generated by 10X Genomics (PBMCs 10,246 nuclei and Skeletal muscle 33,862 nuclei). Our results provide strong evidence that the chromatin peak overlaps the CD45 /rs558096054 (mQTL) for LPC-O-16:0 and the T2D GWAS signal map at the exact chromosomal position, overlaps the open chromatin region at CD45, and that cell type-specific ATAC peaks were seen in T cells and monocytes within the key variant rs558096054 (mQTL) and nearby regions.

Using single-cell variant association and Bayesian fine-mapping, we identified several variants within the *MAP3K1* locus with evidence of cell-type-specific association. Among these, rs885160, an intronic eQTL for *MAP3K1*, showed a strong association in CD8+ NKT-like cells (β<u>+SE</u> = 0.03±0.004, p = 9.20 × 10^-18^) and had a PIP of 1.00, indicating a high posterior probability of inclusion in the underlying association signal (**Supplementary Table 2**). Consistent with its overlapped accessible chromatin region in the snATAC-seq data, with prominent cell-type-specific ATAC-seq peaks, particularly in skeletal muscle, supporting its potential regulatory role at the *MAP3K1* locus (**Figure 5**). Other variants, including rs77443819, rs832583, rs2530927927, and rs3099460, also showed strong cell-type-specific associations and PIP values approaching or equal to 1.00 (**Supplementary Table 2**). Notably, these variants were not in linkage disequilibrium (LD) with one another, suggesting that the observed signals were not attributable to a single LD block and may represent independent genetic signals. Also, the key intronic variant (rs1491150559) associated with increased T2D risk was expressed in memory CD4+ T cells and had an average PIP score of 0.69 and 0.50 in GWAS and scRNA data, respectively (**Supplementary Table 2**). This variant also showed stronger open chromatin accessibility in both immune and skeletal muscle cell types (**Figure 5**). In contrast, the established T2D GWAS variant rs7724841 showed a modest association in memory CD4+ T cells (β±SE = −0.02±0.004, p = 9.04 × 10^-4^) but had a very low scRNA-seq PIP (4.0 × 10^-6^) (**Supplementary Table 2**), indicating limited support for rs7724841 as the variant driving the single-cell association signal. Interestingly, rs7724841 had a substantially higher PIP of 0.99 in the T2D GWAS fine-mapping analysis, suggesting that the GWAS signal and the cell-specific molecular association may implicate different variants within the *MAP3K1* locus. Consistent with its low scRNA-seq PIP, rs7724841 did not show chromatin accessibility in the snATAC-seq data, suggesting a relatively closed chromatin state at this position (**Figure 5**). Conversely, the upstream transcript variant rs72758040 overlapped an accessible chromatin region in the snATAC-seq data but showed essentially no evidence of association in the scRNA-seq analysis (β = −2.8 × 10^-5^, p = 0.99; with a very low PIP = 2.0 × 10^-8^). Together, the integration of single-cell genetic associations, Bayesian fine-mapping, and chromatin accessibility prioritizes rs885160 as a candidate functional regulatory variant at the *MAP3K1* locus, while demonstrating that the lead T2D GWAS variant rs7724841 and an accessible upstream variant, rs72758040, do not show concordant evidence across molecular datasets (**Supplementary Table 2 and Figure 5**).

**FIGURE 5:**
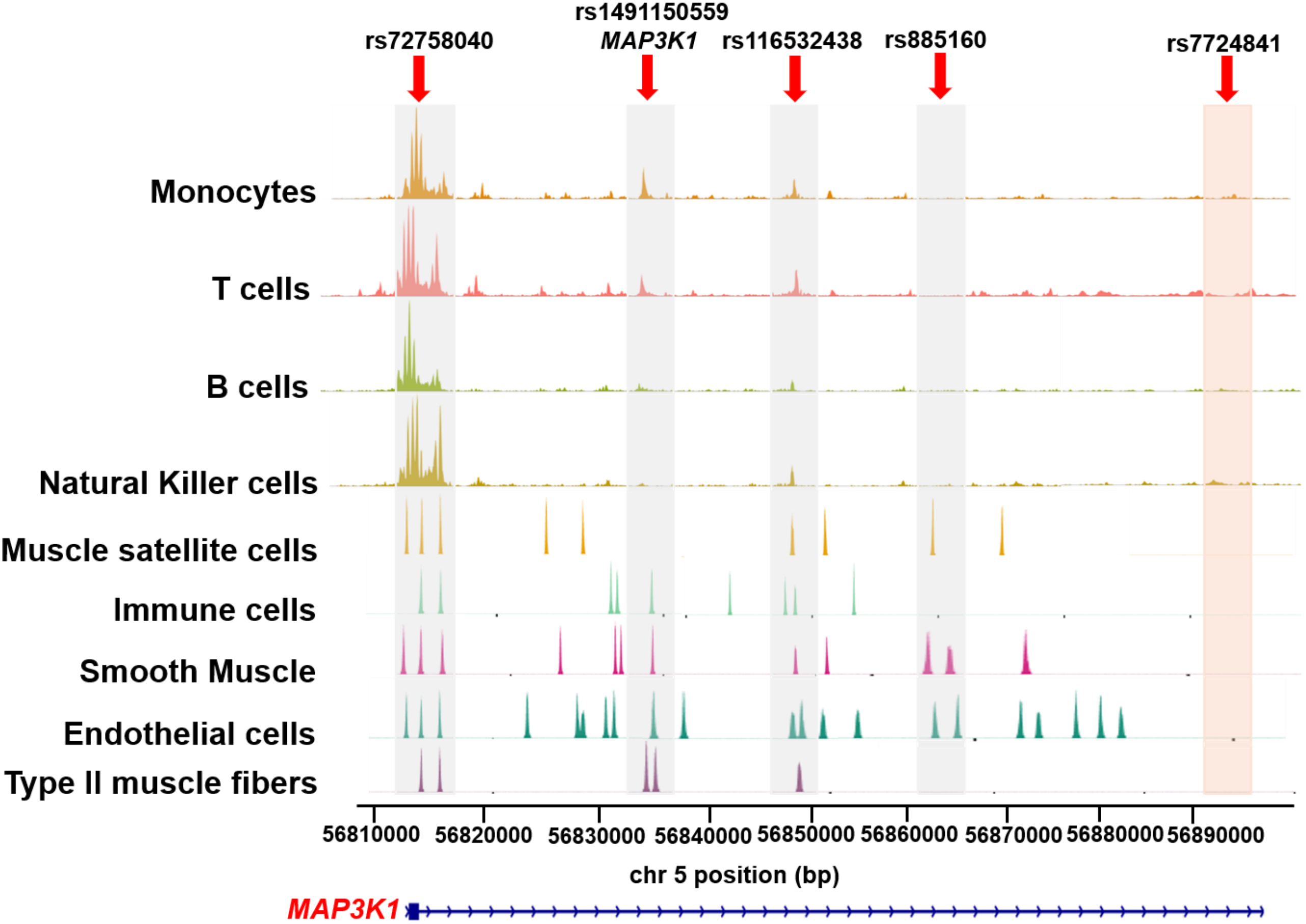
Using snATAC-seq data generated by 10X Genomics (PBMCs 10,246 nuclei and Skeletal muscle ∼500,000 nuclei). Our results provide strong evidence that the chromatin peak overlaps the *MAP3K1*/rs885160 (eQTL) and that cell type-specific ATAC peaks showed peak intensity in skeletal muscle cell types. The T2D GWAS variant rs7724841 had no ATAC peaks symbolizing closed chromatin structure.

### Cell-type-specific chromatin accessibility at the PTPRC and MAP3K1 locus and overlapping variants

To determine the epigenetic regulatory landscape governing the *PTPRC* (CD45) and *MAP3K1* loci on chromosomes 1 and 5, respectively, chromatin accessibility profiles (ATAC-seq) were analyzed across nine distinct immune and skeletal muscle cell lineages: monocytes, T cells, B cells, NK cells, muscle satellite cells, immune cells, smooth muscle, endothelial cells, and type II muscle fibers. Epigenomic profiling of the CD45 locus revealed highly cell-type-specific open chromatin landscapes that intersect directly with three functional genetic variants. The variant (rs114581903), located near the transcriptional start site, overlaps a prominent, lineage-specific open chromatin peak restricted to hematopoietic cell lineages, showing the highest accessibility signal in monocytes, B cells, and T cells, while being completely absent in smooth muscle and muscle fibers. The LPC O-16:0-associated variant (rs558096054) located downstream of the *PTPRC* (CD45) gene sits beneath a ubiquitous regulatory hub. We observed dense open-chromatin peaks across nearly all profiled compartments, with the strongest signal amplitudes in T cells, endothelial cells, and type II muscle fibers. The distant variant (rs16843838) selectively coincides with an accessible peak shared uniquely by lymphoid and myeloid cells (monocytes, T cells, B cells, and natural killer cells), but completely lacks open chromatin signals across skeletal muscle cell types (**Figure 4D**). These variant-dense regulatory hubs not only show cell type-specific chromatin accessibility but also participate in long-range transcriptional control. Significant chromatin loops were observed connecting this variant-enriched open region to the following target loci (*DENND1B*, *LHX9*, *NEK7*, *C1orf53*). These multi-loop spatial interactions suggest that the non-coding variants, particularly rs558096054 and rs16843838, may function as cell-type-specific cis-regulatory elements that modulate not only CD45/*PTPRC* but also a broader network of target genes involved in immune signaling and cellular homeostasis (**Figure 4D**). snATAC-seq profiling identified three regions of interest at the *MAP3K1* locus marked by rs72758040, rs1491150559, and rs885160, with distinct cell-type-specific patterns of chromatin accessibility. The rs72758040 region showed prominent accessibility across immune cell populations and skeletal muscle cell types, whereas rs1491150559 and rs885160 displayed greater accessibility in skeletal muscle and vascular-related cell types. Notably, rs885160 overlapped an accessible chromatin region with prominent peaks in muscle satellite cells, smooth muscle, and endothelial cells. Together, these findings highlight distinct cellular contexts of chromatin accessibility across the three *MAP3K1*-associated regions (**Figure 5**). In contrast, the T2D-associated GWAS variant rs7724841 showed no ATAC-seq signal across the examined cell types, consistent with a relatively inaccessible or closed chromatin state at this variant (**Figure 5**).

## Discussion

In this study, we used single-cell transcriptomic, chromatin accessibility, genetic colocalization, and fine-mapping approaches to characterize cellular and regulatory features associated with cardiometabolic disease. We focused on genomic regions we and others have previously identified using GWAS, Mendelian Randomization, and colocalization approaches. Analysis of 77,730 PBMCs identified 11 major immune cell populations. Despite this overall consistent integration, we observed differences in immune-cell composition between disease groups, including a higher proportion of classical monocytes in cases and higher proportions of naïve CD4+ T cells and CD8+ NKT-like cells among obese individuals. These findings suggest that disease status and obesity are associated not only with transcriptional alterations within individual immune populations but also with changes in the cellular composition of the circulating immune milieu.

Monocytes mediate systemic inflammation and can participate in endothelial activation, tissue infiltration, and vascular remodeling (32). The increased expression of classical monocytes in these cases is consistent with an altered innate immune state accompanying cardiometabolic disease. Studies have shown that circulating monocytes are closely linked to cardiovascular risk in patients with T2D (33, 34). The differences observed in obesity further underscore the importance of considering adiposity as a phenotypic marker when interpreting immune-cell transcriptional profiles (35). Cell type differences showing the increase of T cells in obese individuals further substantiate the role of T cells as critical modulators of the immune dysregulation governing cardiometabolic disease pathophysiology (36).

At the transcriptional level, we identified several genes that differed between cases and controls across immune-cell populations. Among these, *MAP3K1* showed particularly consistent differential expression across lymphoid populations, with significantly higher expression in both B and T cells in cases. *MAP3K1* encodes a mitogen-activated protein kinase that regulates signaling pathways, cellular responses to extracellular stimuli, proliferation, differentiation, and stress (37). As a GWAS gene, *MAP3K1* is associated with multiple phenotypes including breast cancer (38), inflammatory biomarkers (C-Reactive protein), T2D (MAGIC consortium) (13), body height, and TG levels (39). It regulates cardiac myocytes and their increased sensitivity to apoptosis (40). Its increased expression across immune cells may therefore reflect altered intracellular signaling mediated cell death associated with the disease state. Detection of *MAP3K1* expression in pancreatic mesenchymal, endothelial, and immune populations further supports its ubiquitous expression across multiple cell types and sheds light on the pathophysiology of cardiometabolic diseases. Our analysis of snATAC-seq, *MAP3K1*, a variant (rs1491150559) originally identified as associated with lymphocyte telomere length and T2D using GWAS, Mendelian randomization, and colocalization study, was found to reside within a chromatin-accessible region (showing ATAC-seq peaks) which also appear to act like a regulatory variant affecting eQTL targeting the same gene by influencing the chromatin activity in both hematopoietic lineages (monocytes and T cells) and myogenic lineages (muscle cells) (**Figure 5**). At the same time, another variant within the GWAS locus (rs885160) and 30Kb from rs1491150559 showed high chromatin accessibility to muscle-specific pioneer transcription factors (such as MyoD, Myf5, or MEF2), while chromatin remained tightly closed in blood cells (monocytes, T cells, B cells, and NK cells).

Our previous genetic analyses provided a complementary perspective by identifying convergence between the LPC O-16:0 metabolite-associated locus and cardiometabolic disease-associated variation at the *PTPRC* region (7). *PTPRC*, or CD45, encodes a receptor-type protein tyrosine phosphatase that is broadly expressed in hematopoietic cells and regulates antigen-receptor and cytokine signaling (41). The identification of the metabolite QTL locus (CD45/*PTPRC*) for LPC O-16:0, represented by the intronic rs558096054 variant and its causal association with CAD and T2D determined by Mendelian randomization and colocalization analysis, suggested that variation in this regulatory region may represent a molecular link between lipid metabolism and immune-related pathways relevant to cardiometabolic disease. Importantly, colocalization and association analyses alone do not establish that *PTPRC* is the causal gene or a QTL for LPC O-16:0 that mediates the relationship between the variant, CAD and T2D. Rather, these findings prioritize the CD45/*PTPRC* locus for functional investigation. Functional chromatin accessibility analysis further strengthened this interpretation by showing marked cell-type specificity of regulatory elements surrounding the associated variants. Interestingly, our mQTL variant (rs558096054) fell within a broadly accessible regulatory region, with strong accessibility across several immune and skeletal muscle cell types, including T cells, endothelial cells, and type II muscle fibers. This broader accessibility profile may indicate that this locus participates in regulatory activity across multiple cellular environments. In contrast, another independent SNP, rs16843838 (not in LD with our lead variant R2 0.004), resides in a highly tissue-specific enhancer, and chromatin at this locus is accessible only in the presence of hematopoietic transcription factors (NFAT, FOXP3, PAX5, GATA3, EBF1, etc.) and is shut down in skeletal muscle cells. These findings provide an epigenomic context in which non-coding variation could influence gene regulation in specific immune-cell populations rather than exerting uniform effects across tissues. Such heterogeneity may be particularly relevant for complex cardiometabolic phenotypes, in which immune, endothelial, and metabolic tissues interact extensively. Beyond influencing cell-type-specific chromatin activity, both variants, rs558096054 and rs16843838, appear to disrupt binding sites for structural proteins or activation complexes required to form the physical loop. Without this interaction, the TSS architecture would collapse, and the region would lose its open chromatin signature in skeletal muscle cell types and also in NK cells of PBMCs (**Figure 4D**). Chromatin looping further supports the idea that these regulatory regions may participate in long-range gene regulation. Interactions between the variant-containing accessible regions and *DENND1B*, *LHX9*, *NEK7*, and *C1orf53* suggest that the functional consequences of variation at this locus may extend beyond *PTPRC* itself to downstream genes/networks affected by cell-type-specific chromatin accessibility for recruiting transcription factors. Several of these genes have biological functions related to immune signaling, cellular regulation, or inflammatory processes, providing a regulatory framework connecting non-coding genetic variation with immune and cardiometabolic phenotypes (42–44). In this study, convergent mQTL, GWAS, and snATAC-seq signals at CD45 /rs558096054 identified a regulatory hotspot linking immune cells, lipid metabolism, and cardiometabolic disease.

This study has many strengths: first, integrating scRNA sequencing for post-GWAS characterization of genetic loci enabled an understanding of cellular heterogeneity. Genetic colocalization prioritized potentially shared molecular signals. Chromatin accessibility profiling strengthened the functional interpretation of genetic associations by identifying cell-type-specific open chromatin regions overlapping disease-associated variants, thereby providing evidence for their potential regulatory activity. Using multiple validation datasets across tissue types also enabled us to distinguish broadly accessible regulatory regions of genes of interest preferentially active in immune-cell populations. Together, these approaches provided a more comprehensive framework for interpreting non-coding genetic variation and its potential relationship with cardiometabolic phenotypes. Limitations include the limited number of GWAS regions evaluated, focusing on *PTPRC*/CD45 and *MAP3K1*; however, these findings validate the functional role of *PTPRC*/CD45 in the immunogenetic pathway identified in our previous metabolome GWAS, providing evidence for precision-based therapeutic targeting. Another limitation is the lack of single-cell ATAC-seq datasets by disease and ethnicity for validation studies, because the findings from the publicly available datasets have not yet been published, so the data identifiers were limited to cell types. ATAC-seq datasets were limited to PBMCs and skeletal muscle cells; data on other relevant cardiometabolic tissues such as pancreas, adipose, and other tissues would clarify tissue-specific effects in these regions, which are not currently available. Moreover, differences in cell abundance can influence bulk or aggregated transcriptional comparisons even after accounting for cellular identity. Another limitation was that this study relied on publicly available scRNA-seq and snATAC-seq datasets to investigate the genetic variants examined in our analysis. The availability and completeness of the input files limited the ability to perform comprehensive genotype-level analyses and robustly estimate PIPs for all candidate variants. Finally, the genetic, transcriptomic, and chromatin findings do not establish causality on their own. Functional studies in relevant cell types are needed to validate these results and determine their tissue- and context-specific role.

Despite these limitations, our study provides, for the first time, new information on the functional characterization of two post-GWAS regions (CD45 and *MAP3K1*) using single-cell ATAC-seq and RNA-seq analysis, providing proof-of-concept evidence for defining the functional role of non-coding variants in affecting chromatin activity and gene regulation in a cell-type-specific manner. Our study exclusively highlights the role of homeostatic cell lineages in upregulated immune activation or muscle-specific shutdown of chromatin accessibility in response to epigenetically regulated chromatin activity and/or gene-regulation signals identified in earlier GWAS. However, these results need further validation by luciferase reporter assays and CRISPR experiments to fully define their cell type-specific role in disease pathophysiology.

In conclusion, our data provides conceptual evidence for the power of single-cell multi-omics assays to characterize the role of non-protein-coding GWAS variants in cardiometabolic disease. The major findings suggest an immune regulatory network acting in a cell-type-specific manner that drives cardiometabolic disease in these genetic regions. Differential expression of *MAP3K1* across immune and pancreatic cell populations provides an important cellular context for a gene previously linked to T2D through population-level genetic studies. It suggests that *MAP3K1* may contribute to cardiometabolic disease through altered signaling within the immune-cell milieu. In parallel, post-GWAS characterization of the LPC O-16:0–CD45 axis using single-cell multiome provides strong support that CD45/*PTPRC* could be an actionable immune–metabolic pathway, highlighting opportunities to design targeted therapeutics centered on immune regulation, lipid metabolism, and vascular processes underlying cardiometabolic disease.

## Data Availability

The single-cell RNA-sequencing data analyzed in this study will be publicly available in the Gene Expression Omnibus (GEO) upon publication.

## Ethics approval and consent to participate

All participants provided written informed consent, and the institutional review board (IRB) approved the study. All study protocols and consent documents were reviewed and approved by the University of Oklahoma Health Sciences Center IRB #2911.

## Consent for publication

Not applicable. This manuscript does not contain any individual person’s data in any form (including individual details, images, or videos) requiring consent for publication.

## Competing interests

The authors have declared that no competing interests exist.

## Funding

The study was in part supported by NIH grants: R01DK118427 (Sanghera) R01DK062370, R01DK129469 (Parker), R01MH136475 and R01CA283826 (Ahituv), and Dr. Geoffrey Altshuler Children’s Hospital Foundation Endowment funds (www.ouhealth.com/oklahoma-childrens-hospital-office-of-philanthro), and funding from Presbyterian Health Foundation of Oklahoma (www.phfokc.com) and P20GM125528 Cellular and Molecular Geroscience CoBRE MACI Core. The funders had no role in study design, data collection and analysis, decision to publish, or preparation of the manuscript.

## Author Contribution

MR performed single-cell library preparation, data curation, and formal data analysis, and contributed to manuscript preparation. KW assisted with single-cell library preparation. SCJP and NA critically reviewed and edited the manuscript. DKS provided overall supervision, contributed to the study conception and design, and played a key role in manuscript development, writing, and critical revision. All authors reviewed and approved the final version of the manuscript.

## Acknowledgments

The authors express gratitude to all the participants for their valuable contributions to this study. We would also like to acknowledge the contribution of Delilah Esama in recruitment of participants.

## Notes

### Competing Interest Statement

The authors have declared no competing interest.

